# Automated aortic kinematic quantification from echocardiograms of pediatric patients with Marfan Syndrome

**DOI:** 10.64898/2026.12.08.26370000

**Authors:** Shubh P. Mehta, Ojas Chaturvedi, Julia Kang, Yewon Choi, Suhani Yadav, Justin Zhao, Joshua Paik, Julian Vuong, Patrick Giolando, Felix Dinklage, Benjamin J. Landis, Craig J. Goergen

## Abstract

Aortic root Z-scores guide surveillance of children with Marfan syndrome (MFS) but do not capture how the root deforms during the cardiac cycle. We developed AI-Optimized Root Temporal Analysis (AORTA), an anatomy-aware spatiotemporal network that extracts frame-wise aortic root geometry from parasternal long-axis echocardiograms. It was trained with annotated echocardiograms from 90 children (45 with MFS, 45 controls) and evaluated by five-fold cross-validation in 36 (18 per group) with cardiologist measurements. AORTA achieved a Dice coefficient of 0.876 and agreed with cardiologist sinus-of-Valsalva diameters (intraclass correlation 0.96; mean absolute error 0.12 cm). Children with MFS had larger and longer roots, lower circumferential and longitudinal Green–Lagrange strain, and less negative radial strain. In leave-one-out logistic regression, adding strain and heart rate to Z-scores increased the area under the receiver operating characteristic curve from 0.938 to 0.966. The results show cycle-resolved echocardiography offers an automated framework for aortic phenotyping in children.

## Introduction

Marfan syndrome (MFS) is a heritable connective tissue disorder in which progressive aortic root dilation drives cardiovascular morbidity and the need for lifelong surveillance ^1^. In children, aortic dimensions are interpreted relative to body surface area as Z-scores, and measurement protocols have to be rigorous because small differences in acquisition or caliper placement can change the clinical interpretation. ^2^. Diameters and Z-scores are clinically indispensable, but they reduce a vessel structure that deforms with every heartbeat to a few static measurements and do not quantify its expansion, recoil or wall deformation.

The mechanical behaviour of the aorta may carry complementary information. Echocardiographic and longitudinal studies have linked increased aortic stiffness to MFS and to faster aortic enlargement^3;4^. Bringing such measures into routine pediatric surveillance has proved difficult: ultrasound image quality varies widely, aortic boundaries are obscured by speckle and acoustic shadowing, and manual frame-by-frame measurement is prohibitively difficult to scale. Damen *et al*. showed that frame-to-frame aortic root diameters can be extracted from the parasternal long-axis (PLAX) view with stabilized feature tracking^5^, establishing that automated, measurement-focused analysis of the root is feasible. A digital biomarker suitable for clinical use must also be reproducible, anatomically constrained, stable over time and tied directly to measurement endpoints.

Deep learning has automated echocardiographic view classification, segmentation and disease prediction ^6–8^. Measurement-oriented analysis of the aortic root needs more than high pixel overlap, however. A model can score well on segmentation metrics while producing boundaries that flicker between frames ^9^ or are anatomically implausible, and such errors propagate directly into diameter and strain estimates. Methodological guidance for clinical artificial intelligence (AI) also calls for participant-level separation of training and test data, transparent validation, reporting of uncertainty and reproducibility^10;11^.

Here we present AI-Optimized Root Temporal Analysis (AORTA), a multitask spatiotemporal network that extracts cycle-resolved aortic root geometry from routine PLAX echocardiograms (Fig. 1). We compared AORTA with general-purpose and echocardiography-specific segmentation models, tested its agreement with cardiologist diameter measurements, characterized cycle-resolved root biomechanics in children with MFS and controls, and examined in a classification analysis whether strain adds to Z-scores in distinguishing the two groups.

**Fig 1.**
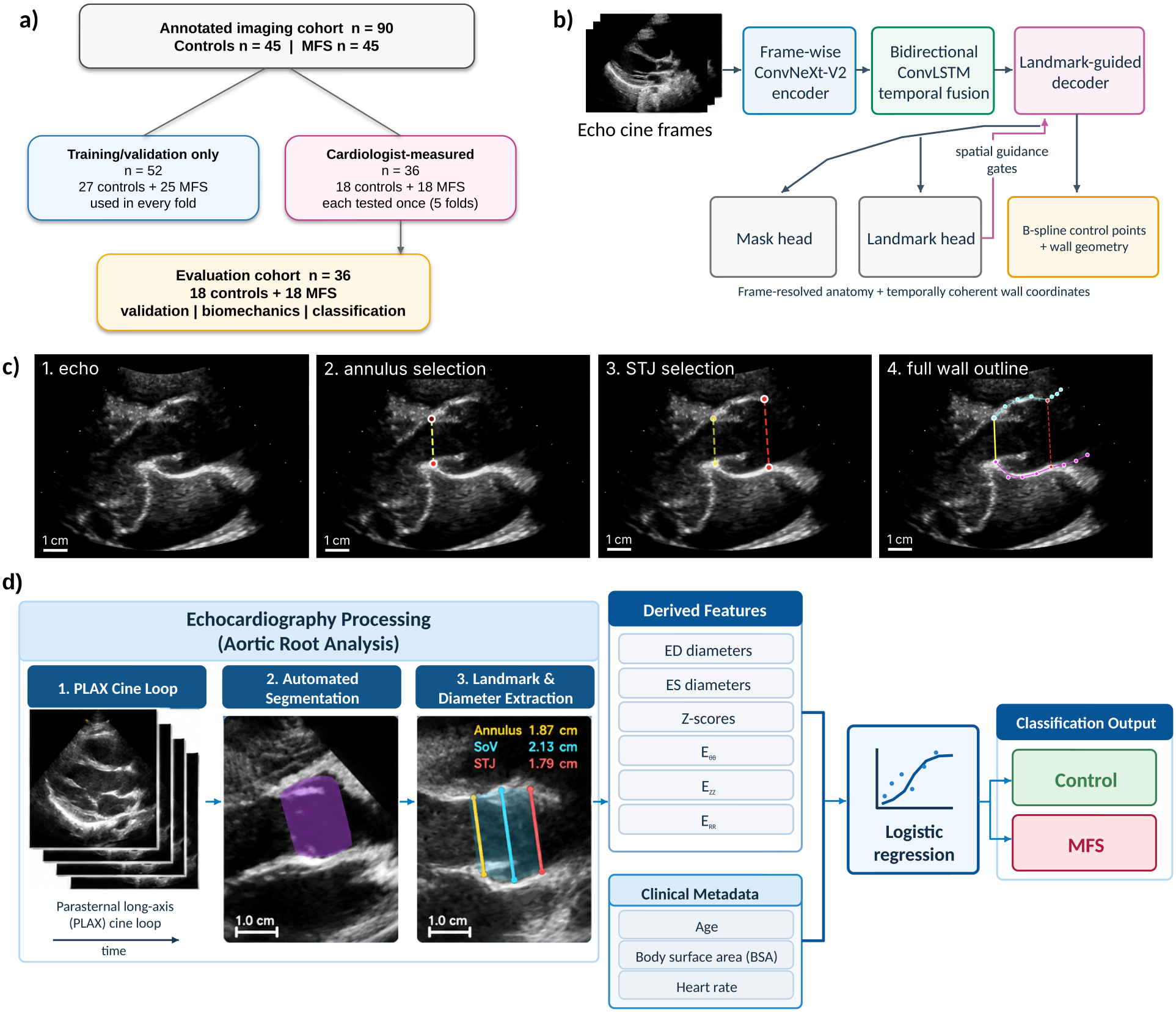
AORTA converts echocardiographic cine loops into cycle-resolved aortic root biomarkers. **a**, Full imaging cohort and participant-level partitions into model-development, held-out test and manually annotated sets. **b**, AORTA architecture, comprising frame-wise ConvNeXt-V2 encoding, bidirectional ConvLSTM temporal fusion, a landmark-guided decoder with spatial guidance gates, auxiliary mask and landmark heads, and B-spline wall-geometry prediction. **c**, Manual annotation workflow, comprising cine selection, annulus selection, STJ selection and full wall outline. **d**, Processing from geometry to biomarkers, comprising segmentation, landmark and diameter extraction, derived features (end-diastolic and end-systolic diameters, body-size-normalized Z-scores, circumferential Green–Lagrange strain *E*_*θθ*_, longitudinal Green–Lagrange strain *E*_*ZZ*_ and incompressibility-derived radial Green–Lagrange strain *E*_*RR*_), clinical metadata and logistic-regression classification. Scale bars, 1 cm. AORTA, AI-Optimized Root Temporal Analysis; AI, artificial intelligence; BSA, body surface area; ConvLSTM, convolutional long short-term memory; ED, end diastole; Echo, echocardiography; ES, end systole; MFS, Marfan syndrome; PLAX, parasternal long axis; SoV, sinus of Valsalva; STJ, sinotubular junction.

## Results

### Study population and analysis cohorts

Participant characteristics are summarized in Table 1. In the full imaging cohort of 45 children with MFS and 45 controls, participants were aged 5–15 years, and the groups did not differ significantly in age (*p* = 0.08), sex, height, weight, body surface area (BSA) or heart rate. Children with MFS had a lower body mass index (BMI; 17.6 *±* 5.0 versus 20.1 *±* 4.8 kg m^*−*2^; *p <* 0.01). In the evaluation cohort (18 per group), ages ranged from 5.0 to 9.6 years and were similar in controls and participants with MFS (6.7 *±* 1.2 versus 6.6 *±* 1.5 years; *p* = 0.57), as were weight, BSA, heart rate and acquisition frame rate. Participants with MFS were taller (1.33 *±* 0.12 versus 1.18 *±* 0.11 m; *p <* 0.01) and the proportion of males did not differ significantly (12/18 versus 9/18; *p* = 0.50).

**Table 1.** Participant characteristics. Values are mean*±* SD or number. *p* values are two-sided Mann–Whitney U tests, except sex (Fisher’s exact test, female versus male). BSA was calculated with the Haycock equation. Heart rate was recorded with vital signs at the echocardiography visit. BMI, body mass index; bpm, beats per minute; BSA, body surface area; MFS, Marfan syndrome; SD, standard deviation.

|  | Full imaging cohort |  |  | Evaluation cohort |  |  |
| Characteristic | Controls (*n* = 45) | MFS (*n* = 45) | *p* | Controls (*n* = 18) | MFS (*n* = 18) | *p* |
|---|---|---|---|---|---|---|
| Age, years | 10.1 ± 4.0 | 8.7 ± 4.0 | 0.08 | 6.7 ± 1.2 | 6.6 ± 1.5 | 0.57 |
| Sex, female/male | 20/25 | 20/25 | 1.00 | 9/9 | 6/12 | 0.50 |
| Height, m | 1.39 ± 0.27 | 1.41 ± 0.29 | 0.81 | 1.18 ± 0.11 | 1.33 ± 0.12 | < 0.01 |
| Weight, kg | 41.6 ± 20.2 | 37.1 ± 19.8 | 0.22 | 25.8 ± 8.3 | 29.1 ± 10.0 | 0.29 |
| BSA, m<sup>2</sup> | 1.25 ± 0.42 | 1.18 ± 0.42 | 0.32 | 0.92 ± 0.18 | 1.03 ± 0.22 | 0.17 |
| BMI, kg m<sup>−2</sup> | 20.1 ± 4.8 | 17.6 ± 5.0 | < 0.01 | 18.3 ± 3.9 | 16.1 ± 3.3 | 0.07 |
| Heart rate, bpm | 80.5 ± 17.4 | 78.8 ± 17.1 | 0.59 | 83.1 ± 12.4 | 80.9 ± 10.6 | 0.34 |

### AORTA provides accurate aortic root segmentation

AORTA was compared with PanEcho, MedSAM2, U-Net and DeepLabV3+ in the 36 participants of the evaluation cohort(Fig. 2; Table 2). AORTA achieved a mean Dice coefficient of 0.876 *±* 0.082, intersection-over-union (IoU) of 0.790 *±* 0.105 and Hausdorff distance of 0.322 *±* 0.171 cm, the highest mean Dice and lowest mean Hausdorff distance among the evaluated models. MedSAM2 had a slightly higher mean IoU (0.793 *±* 0.069). Performance varied between participants, and in some cases a comparator exceeded AORTA’s Dice (Fig. 2c).

**Table 2.** Segmentation and peak sinus-of-Valsalva diameter agreement. Segmentation metrics are mean ± sample SD across 36 participants, each contributing equally. Diameter agreement compares each model’s robust peak SoV diameter with the independent manual maximal diameter; the robust peak is the measured frame nearest the 95th percentile of the valid tracked diameter series. AORTA, AI-Optimized Root Temporal Analysis; AI, artificial intelligence; ICC(2,1), two-way random-effects, absolute-agreement, single-measure intraclass correlation coefficient; IoU, intersection over union; MAE, mean absolute error; SD, standard deviation; SoV, sinus of Valsalva.

| Model | Dice | IoU | Hausdorff, cm | ICC(2,1) | *R*<sup>2</sup> | MAE, cm |
|---|---|---|---|---|---|---|
| PanEcho | 0.861 ± 0.117 | 0.771 ± 0.144 | 0.365 ± 0.275 | 0.712 | 0.208 | 0.383 |
| MedSAM2 | 0.874 ± 0.054 | 0.793 ± 0.069 | 0.759 ± 1.531 | 0.923 | 0.836 | 0.155 |
| U-Net | 0.853 ± 0.142 | 0.766 ± 0.143 | 1.161 ± 3.873 | 0.926 | 0.834 | 0.152 |
| DeepLabV3+ | 0.796 ± 0.112 | 0.679 ± 0.134 | 0.920 ± 0.644 | 0.956 | 0.911 | 0.136 |
| AORTA | 0.876 ± 0.082 | 0.790 ± 0.105 | 0.322 ± 0.171 | 0.961 | 0.925 | 0.120 |

**Fig 2.**
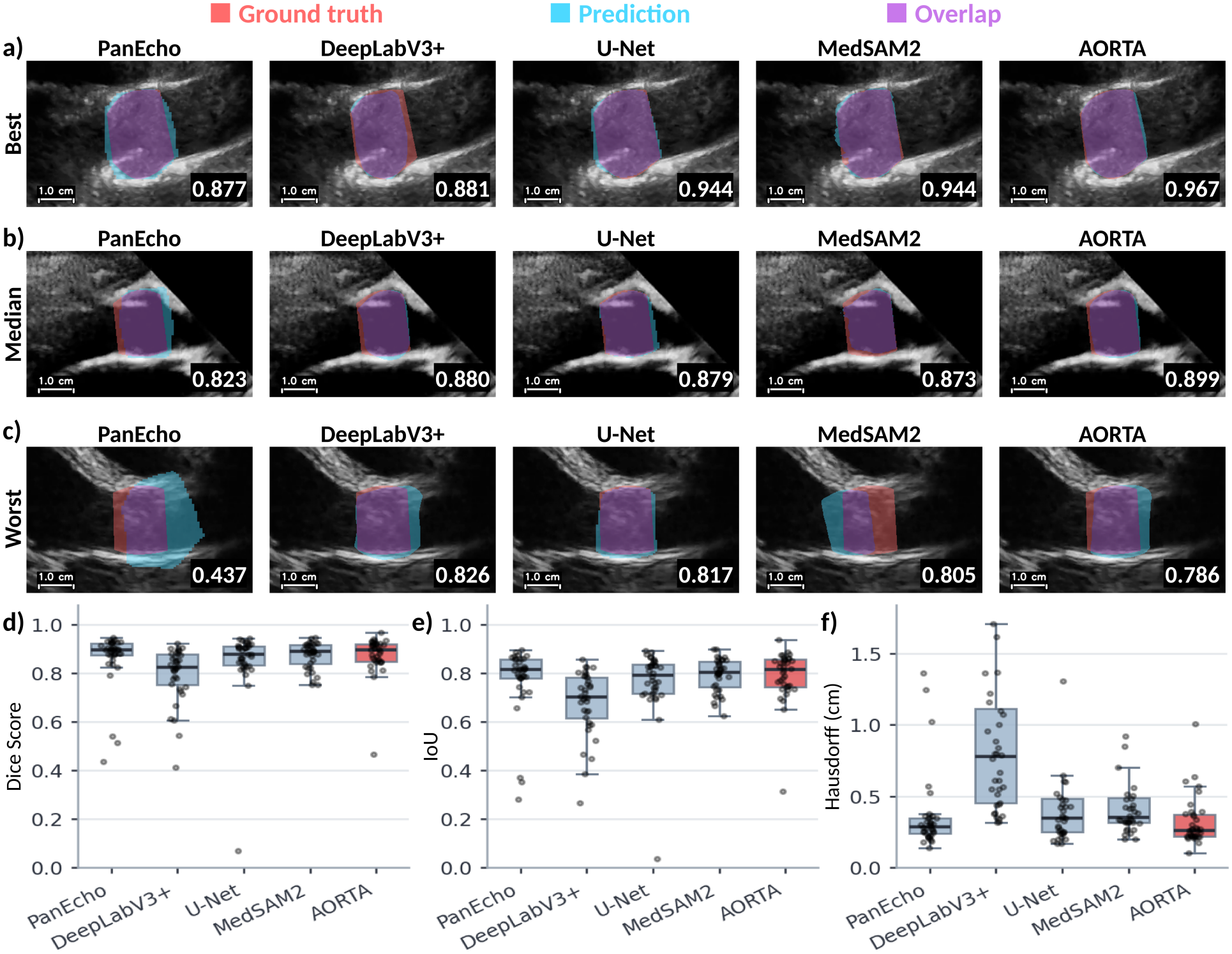
AORTA achieves the highest mean Dice and lowest mean boundary error among the evaluated models. **a–c**, Representative frames from participants with the best (**a**), median (**b**) and worst (**c**) AORTA Dice, selected as described in Methods. Red, ground truth; cyan, prediction; purple, overlap. Labels give frame-level Dice, and models appear in the same order in each row. **d–f**, Participant-level Dice, IoU and Hausdorff distance (cm) for 36 participants per model. Boxes show medians and interquartile ranges, whiskers extend to the furthest values within 1.5 interquartile ranges of the box, and points represent participants. Participant-level distributions for all models over the full range of values are shown in Supplementary Fig. 1. AORTA, AI-Optimized Root Temporal Analysis; AI, artificial intelligence; IoU, intersection over union.

### Automated diameters agree with cardiologist measurements

Robust cycle-peak sinus-of-Valsalva (SoV) diameters were compared with independent manual maximal diameters verified by a board-certified cardiologist (Fig. 3; Table 2). AORTA achieved an intraclass correlation coefficient, ICC(2,1), of 0.961, predictive *R*^2^ of 0.925 and mean absolute error (MAE) of 0.120 cm, the strongest agreement of the evaluated models on all three measures.

**Fig 3.**
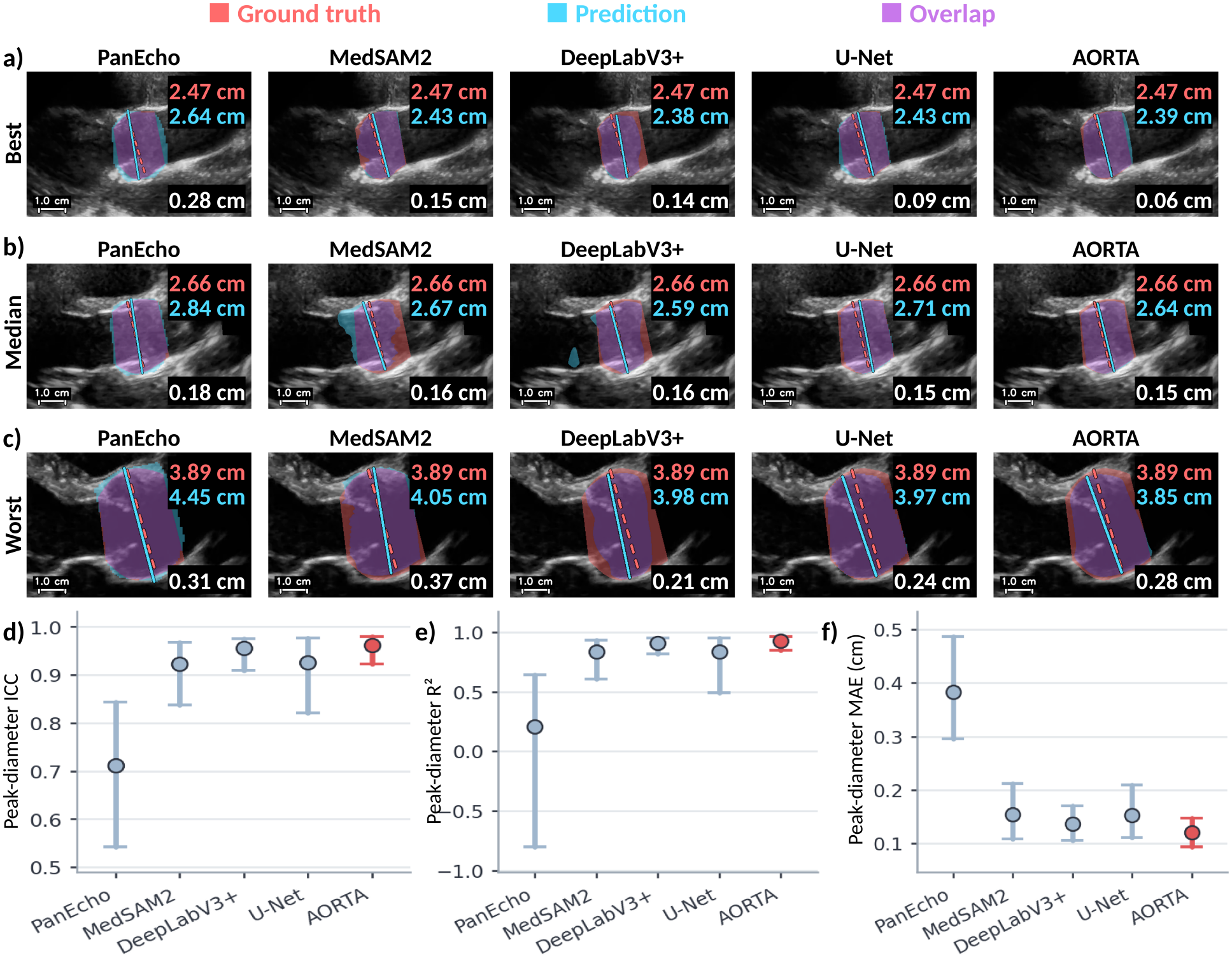
AORTA agrees closely with cardiologist peak-diameter measurements. **a–c**, Representative participants with the best (**a**), median (**b**) and worst (**c**) AORTA cycle-peak diameter error, selected as described in Methods and shown on a common frame for all models. Red dashed and cyan solid calipers indicate manual and predicted SoV diameters, with values at upper right; the value at lower right is each model’s absolute cycle-peak diameter error for that participant. Red, ground truth; cyan, prediction; purple, overlap. **d–f**, Robust cycle-peak ICC(2,1), predictive *R*^2^ and MAE with bootstrap 95% confidence intervals from 2,000 participant resamples. The robust peak is the measured frame nearest the 95th percentile of the valid tracked diameter series. AORTA, AI-Optimized Root Temporal Analysis; AI, artificial intelligence; ICC(2,1), two-way random-effects, absolute-agreement, single-measure intraclass correlation coefficient; MAE, mean absolute error; SoV, sinus of Valsalva.

Regression and Bland–Altman analyses of raw maximal diameters at the SoV, annulus and sinotubular junction (STJ) are shown in Supplementary Fig. 2. Agreement was weaker at the annulus and STJ than at the SoV, and every model overestimated the manual annular and STJ diameters. Representative control and MFS cine overlays are provided in Supplementary Videos 1 and 2.

### Marfan syndrome is associated with larger diameters and altered deformation

Representative end-diastolic and peak-systolic geometry is shown in Fig. 4.

**Fig 4.**
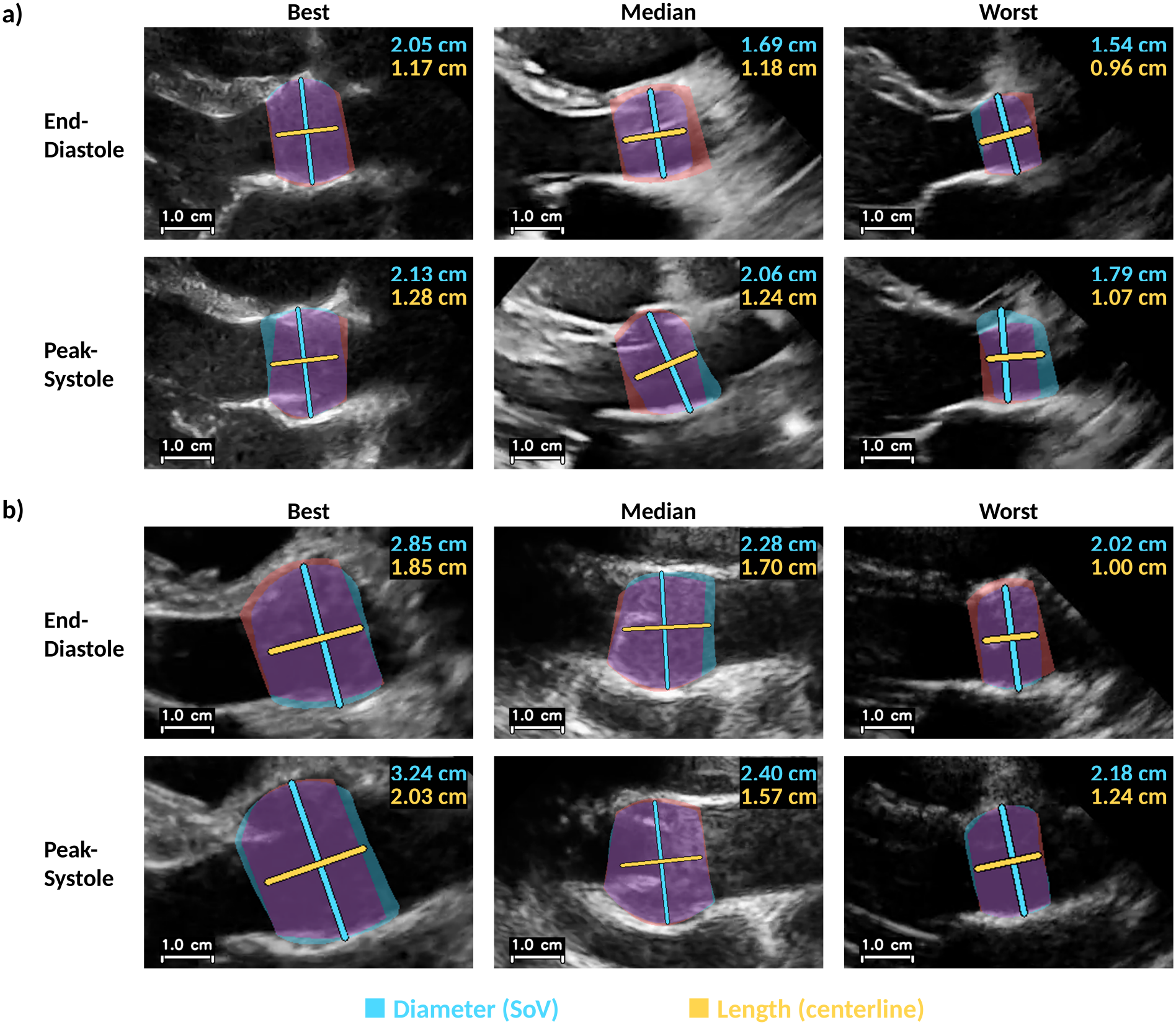
Marfan aortic roots are larger than control roots at end diastole and peak systole. **a**, Controls. **b**, Children with Marfan syndrome. Columns show representative best, median and worst cases ranked by AORTA peak-diameter error against the manual reference, selected as described in Methods. Cyan lines and upper values indicate predicted SoV diameter; yellow lines and lower values indicate centerline length. Red, ground truth; cyan, prediction; purple, overlap. Scale bars, 1 cm. Group comparisons are shown in Fig. 5, Supplementary Fig. 3 and Table 3. AORTA, AI-Optimized Root Temporal Analysis; AI, artificial intelligence; SoV, sinus of Valsalva.

Minimum, mean and maximum diameters were larger in MFS at all three anatomical sites (Fig. 5a; Supplementary Fig. 3; Table 3). Maximum SoV diameter was 2.69 *±* 0.39 cm in MFS versus 1.93 *±* 0.20 cm in controls (*p <* 0.001), and minimum SoV diameter was 2.39 *±* 0.45 versus 1.58 *±* 0.34 cm (*p <* 0.001). Cycle-mean centerline length was also greater in MFS (2.00 *±* 0.35 versus 1.40 *±* 0.19 cm; *p <* 0.001), as were the upper-wall, lower-wall and mean-wall arc lengths (Fig. 5b; Table 3).

**Table 3.** Aortic root dimensions and peak strain in the evaluation cohort. Values are mean*±* SD. *p* values are two-sided Mann–Whitney U tests at *α* = 0.05 with continuity correction, unadjusted for multiplicity. All 36 participants contribute. Cycle-mean lengths are the traced lengths of the centerline and walls averaged over the cycle; mean-wall arc length is the mean of the upper- and lower-wall arc lengths. Strains are dimensionless Green–Lagrange strains. *E*_*θθ*_ uses SoV diameters at the frames of minimum and maximum mean cross-sectional diameter in the tracked cycle. *E*_*ZZ*_ is computed from the extracted centreline length, and *E*_*ZZ*_ and *E*_*RR*_ use the corresponding frames after geometry-consistency filtering. *E*_*RR*_ is computed from 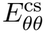, the circumferential strain of the mean of 200 cross-sectional diameters, and *E*_*ZZ*_, and is not an independent measurement. *E*_*θθ*_, *E*_*ZZ*_ and *E*_*RR*_, circumferential, longitudinal and radial Green–Lagrange strain; MFS, Marfan syndrome; SD, standard deviation; SoV, sinus of Valsalva; STJ, sinotubular junction.

| Metric | Site | Controls (*n* = 18) | MFS (*n* = 18) | *p* |
|---|---|---|---|---|
| Minimum diameter, cm | Annulus | 1.29 ± 0.32 | 1.94 ± 0.36 | < 0.001 |
|  | SoV | 1.58 ± 0.34 | 2.39 ± 0.45 | < 0.001 |
|  | STJ | 1.31 ± 0.33 | 2.04 ± 0.36 | < 0.001 |
| Mean diameter, cm | Annulus | 1.47 ± 0.22 | 2.11 ± 0.32 | < 0.001 |
|  | SoV | 1.77 ± 0.27 | 2.58 ± 0.39 | < 0.001 |
|  | STJ | 1.51 ± 0.26 | 2.22 ± 0.34 | < 0.001 |
| Maximum diameter, cm | Annulus | 1.65 ± 0.16 | 2.23 ± 0.35 | < 0.001 |
|  | SoV | 1.93 ± 0.20 | 2.69 ± 0.39 | < 0.001 |
|  | STJ | 1.70 ± 0.18 | 2.35 ± 0.37 | < 0.001 |
| Cycle-mean length, cm | Centerline | 1.40 ± 0.19 | 2.00 ± 0.35 | < 0.001 |
|  | Upper-wall arc | 1.61 ± 0.20 | 2.31 ± 0.45 | < 0.001 |
|  | Lower-wall arc | 1.45 ± 0.21 | 2.11 ± 0.41 | < 0.001 |
|  | Mean-wall arc | 1.53 ± 0.20 | 2.21 ± 0.39 | < 0.001 |
| Peak *E*<sub>*θθ*</sub> | SoV | 0.40 ± 0.63 | 0.16 ± 0.10 | 0.038 |
| Peak *E*<sub>*ZZ*</sub> | Centerline | 0.16 ± 0.16 | 0.03 ± 0.11 | 0.007 |
| Peak *E*<sub>*RR*</sub> (derived) | Global | −0.23 ± 0.11 | −0.12 ± 0.10 | 0.004 |

**Fig 5.**
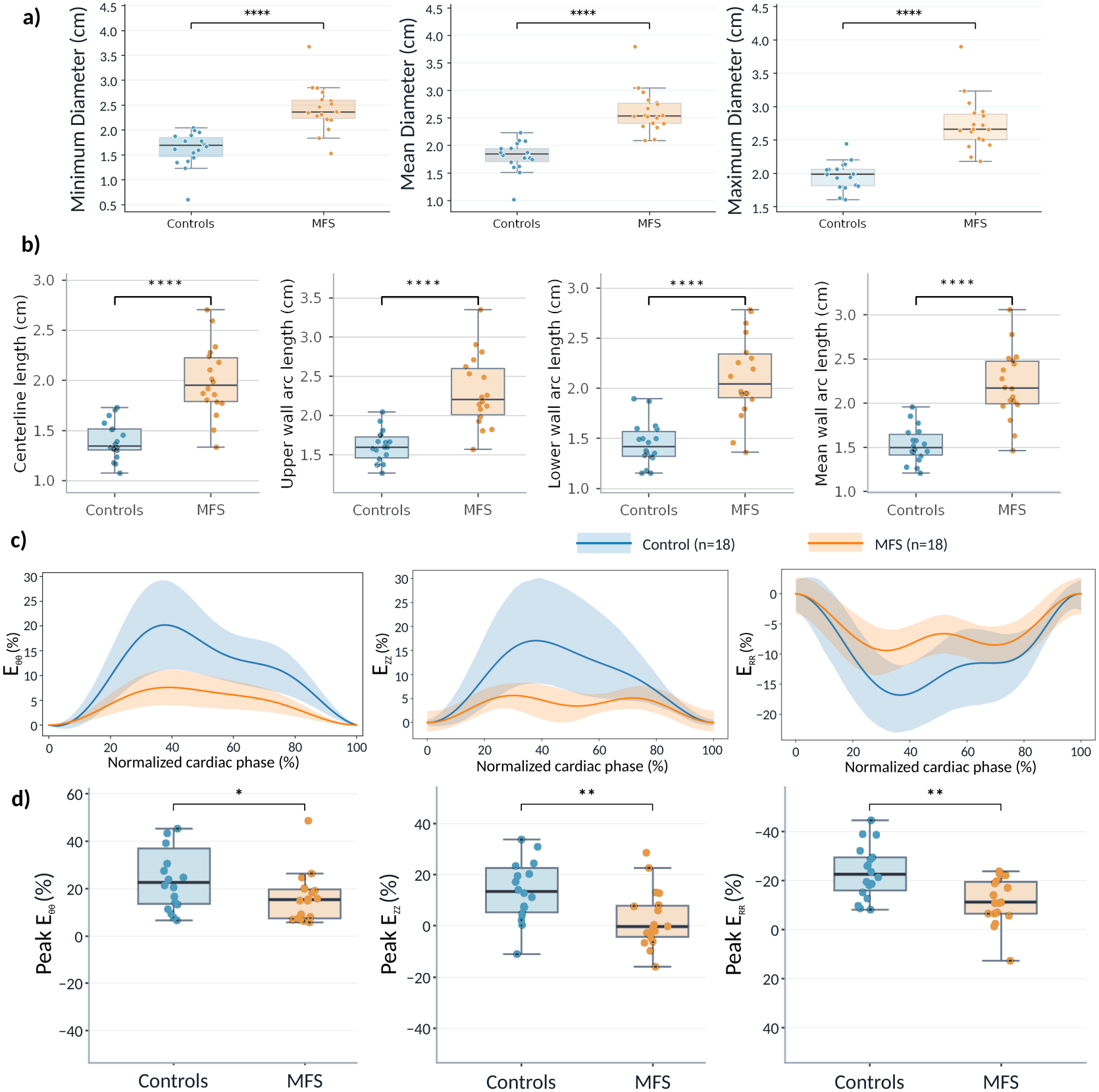
Marfan syndrome is associated with larger aortic diameters, lower circumferential and longitudinal strain, and less negative radial strain. **a**, Minimum, mean and maximum SoV diameters. **b**, Cycle-mean centerline, upper-wall, lower-wall and mean-wall arc lengths. **c**, Circumferential, longitudinal and radial strain over the normalized cardiac cycle in controls (blue) and children with Marfan syndrome (orange); lines show group trajectories and shaded bands show between-participant variability. **d**, Peak SoV *E*_*θθ*_, centerline *E*_*ZZ*_ and signed *E*_*RR*_; the *E*_*RR*_ axis is inverted, and the vertical axis ranges are limited for legibility (Methods). Reference and evaluation frames are defined in Methods. In panels a, b and d, *n* = 18 per group, boxes show medians and interquartile ranges, whiskers extend to the furthest values within 1.5 interquartile ranges of the box, and dots represent participants. Two-sided Mann–Whitney U tests with continuity correction, unadjusted for multiplicity; ^*\**^*p <* 0.05, ^*\*\**^*p <* 0.01, ^*\*\*\**^*p <* 0.001, ^*\*\*\*\**^*p <* 0.0001. *E*_*θθ*_, *E*_*ZZ*_ and *E*_*RR*_, circumferential, longitudinal and radial Green–Lagrange strain components; MFS, Marfan syndrome; SoV, sinus of Valsalva.

Across the cardiac cycle, circumferential and longitudinal deformation were attenuated in MFS (Fig. 5c). Peak longitudinal strain *E*_*ZZ*_ was lower in MFS (0.03 *±* 0.11 versus 0.16 *±* 0.16; *p* = 0.007), and derived radial strain *E*_*RR*_ (Methods) was correspondingly less negative (*−*0.12 *±* 0.10 versus −0.23 *±* 0.11; *p* = 0.004). Peak circumferential strain *E*_*θθ*_ at the SoV was also lower in MFS (0.16 *±* 0.10 versus 0.40 *±* 0.63; median 0.15 versus 0.23; *p* = 0.038; Fig. 5d; Table 3).

### Combining Z-scores, strain and heart rate gives the highest exploratory discrimination

Seven leave-one-out cross-validated logistic-regression models were evaluated, using combinations of diameters (D), Z-scores (Z), strain (S) and heart rate (H) (Fig. 6; Supplementary Fig. 4; Table 4). Diameters and Z-scores alone gave empirical out-of-fold areas under the receiver operating characteristic (ROC) curve (AUCs) of 0.917 and 0.938, and heart rate alone 0.506. Adding strain left the diameter model unchanged and raised the Z-score model to 0.941, and the Z+S+H model gave the highest AUC (0.966; bootstrap 95% confidence interval 0.896–1.000), with sensitivity of 0.944 and specificity of 1.000 at a probability threshold of 0.50. In this model, Z-scores accounted for 75.6% of the normalized coefficient weight, heart rate for 13.3% and strain for 11.2% (Fig. 6d).

**Table 4.** Leave-one-out discrimination of MFS from controls (36 participants). AUC is the mean*±* SD of the participant-level bootstrap distribution; empirical AUCs are shown in Fig. 6. Sensitivity and specificity use the prespecified probability threshold of 0.50. D, minimum and maximum diameters at the annulus, SoV and STJ; Z, the corresponding Z-scores; S, peak *E*_*θθ*_, *E*_*ZZ*_ and *E*_*RR*_; H, heart rate. AUC, area under the receiver operating characteristic curve; *E*_*θθ*_, *E*_*ZZ*_ and *E*_*RR*_, circumferential, longitudinal and radial Green–Lagrange strain; MFS, Marfan syndrome; SD, standard deviation; SoV, sinus of Valsalva; STJ, sinotubular junction.

| Feature set | AUC, mean ± SD | Sensitivity | Specificity |
|---|---|---|---|
| Diameters (D) | 0.921 ± 0.057 | 0.833 | 0.889 |
| Z-scores (Z) | 0.939 ± 0.045 | 0.833 | 0.889 |
| Heart rate (H) | 0.506 ± 0.101 | 0.500 | 0.500 |
| D + S | 0.913 ± 0.057 | 0.833 | 0.889 |
| D + Z | 0.939 ± 0.054 | 0.833 | 0.944 |
| Z + S | 0.942 ± 0.041 | 0.833 | 0.889 |
| **Z + S + H** | **0.966** ± **0.035** | **0.944** | **1.000** |

**Fig 6.**
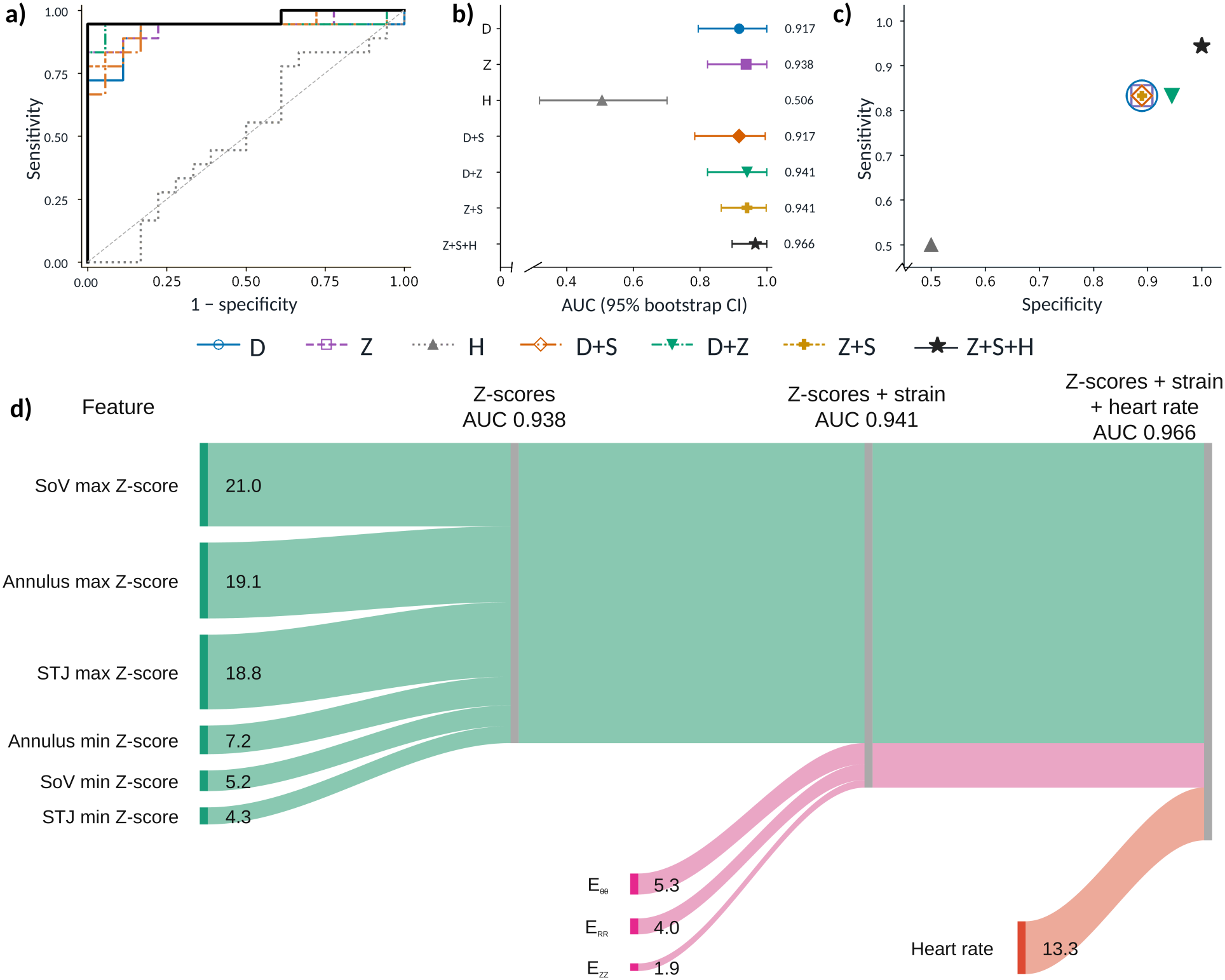
Combining Z-scores, strain and heart rate yields the highest AUC in the exploratory classifier analysis. **a**, Pooled leave-one-out ROC curves for seven logistic-regression feature sets. **b**, Empirical AUCs with bootstrap 95% confidence intervals; the AUC axis is broken. **c**, Sensitivity and specificity at a probability threshold of 0.50, with broken axes. Coincident operating points are plotted at their exact coordinates with nested markers, without jitter. D, diameters; Z, Z-scores; S, strain; H, heart rate. **d**, Normalized mean absolute standardized coefficients of the Z+S+H model, shown as percentage contributions of Z-score (green), strain (pink) and heart-rate (salmon) features; widths and labels describe the fitted model and do not represent causal effects. *n* = 18 per group. Table 4 reports the mean *±* SD of the bootstrap AUC distribution. AUC, area under the ROC curve; CI, confidence interval; *E*_*θθ*_, *E*_*ZZ*_ and *E*_*RR*_, circumferential, longitudinal and radial Green–Lagrange strain; ROC, receiver operating characteristic; SD, standard deviation; SoV, sinus of Valsalva; STJ, sinotubular junction.

## Discussion

Here we developed a spatiotemporal deep-learning network that tracks aortic root wall geometry throughout the cardiac cycle on routine pediatric PLAX echocardiograms (AORTA). Cycle-peak SoV diameters agreed with independent cardiologist measurements more strongly than those of any comparator model. In children with MFS, the aortic root was approximately 40% larger in both diameter and length and showed lower circumferential and longitudinal strain compared with age- and sex-matched controls with normal aortic sizes and no known genetic risk for aortopathy. To our knowledge, AORTA is the first deep-learning model capable of quantifying aortic root diameter, length, and multicomponent strain frame-by-frame via echocardiograms from children.

This agreement compares favorably with previously reported automated tools, most of which were developed in adults and report a single value per study. PanEcho reported aortic root MAEs of 2.2–2.8 mm ^12^, and us2.ai (a commercially available tool with FDA clearance) achieved an SoV ICC of 0.85 against expert readers ^13^. AORTA’s MAE also lies within the 0.5–2.0 mm inter-reader differences of the highly controlled randomized Pediatric Heart Network (PHN) Marfan trial, although its ICC remains modestly below the cardiologists’ reported inter-observer value of 0.989^2^ at the SoV. PanEcho, trained predominantly on adults, had the largest error of our dataset (MAE 3.8 mm). This is consistent with reduced performance of adult-trained models seen in children ^14^. MedSAM2 matched AORTA in overlap (Dice 0.874), but had more than twice its Hausdorff distance and a 29% larger MAE, indicating that overlap metrics alone do not determine wall accuracy.

For strain estimation, frame-to-frame stability is more important than overlap. Enforcing temporal consistency removes contour inconsistency in echocardiographic segmentation with little change in Dice scores^9^, and recurrent networks have improved aortic distensibility estimates in cine cardiovascular magnetic resonance (CMR)^15;16^. AORTA extends this approach to pediatric echocardiography and complements feature-tracking methods ^5^. Its Dice margin over PanEcho, U-Net and DeepLabV3+ (0.015–0.080) suggests that landmark guidance and the B-spline shape constraint also contribute.

The measured diameters are physiologically reasonable. A pediatric CMR reference equation predicts a sinus diameter of approximately 1.9 cm at the mean BSA of our control patients ^17^, close to the observed 1.93 cm. As expected, the MFS value (2.69 cm at a mean age of 6.6 years) is similar to that of an unselected pediatric MFS cohort at first echocardiogram (2.57 cm at 5.7 years) ^18^. The MFS group was 13% taller and had 12% greater BSA, differences that cannot account for a 35–40% larger aortic root. The control SoV-to-annulus ratio (1.17) was lower than the ratio of approximately 1.5 reported in adults ^19^. The overestimation of annular and STJ diameters shared by all five models is most likely due to the differences between a mask-derived luminal width and the hinge-point convention used for pediatric caliper measurement^20^, rather than a limitation specific to AORTA.

Strain values in the literature are dependent on both type and reference frame. For example, speckle-tracking echocardiography frequently utilizes engineering or linear strain relative to end-diastole ^21^, and values differ between vendors ^22^. Pediatric CMR reference data can be used to report circumferential Green–Lagrange strain of approximately 0.18–0.24 at 10 years, and higher values in younger, more distensible aortas ^23;24^. The control median falls within this range (0.23) and the MFS median slightly below it (0.15). The direction of the difference between groups is consistent with reduced root strain in non-dilated children with MFS or Loeys–Dietz syndrome ^25^, reduced aortic distensibility in young patients with MFS ^3;26^, and ascending-aortic strain of 5.8% versus 13.0% in a mixed-age cohort ^27^.

Reduced longitudinal strain has previously been linked to clinical outcomes in MFS. In an adult CMR study, proximal-aortic longitudinal engineering strain was 0.148 in controls and 0.087 in patients with MFS, and lower values predicted faster root growth and aortic events, whereas circumferential engineering strain did not ^28^. Our control longitudinal strain mean (0.16) is comparable to that CMR value, while the MFS value (0.03) is lower than in adults with MFS. The impact of aging on aortic root strain metrics is currently not well understood. Echocardiography provides a higher temporal frame-to-frame resolution compared with CMR, which may influence the degree of correlation in functional metrics between these imaging modalities. Because peak strain is based on only maximum and minimum diameters, participant-level offsets can cancel. Root length, however, depends on lateral localization of its end points, where ultrasound resolution is coarser^29;30^, and the minimum-diameter reference frame precedes electrocardiographic end-diastole^21;31^. The *E*_*ZZ*_ magnitude should therefore be interpreted cautiously, although its direction is consistent with clinical and preclinical evidence.

Preclinical studies support both the direction of these findings and the larger longitudinal deficit.

In *Fbn1* ^*mgR/mgR*^ mice, ascending-aortic circumferential strain fell from 16–17% to 4.5–4.9% and correlated with elastin fragmentation ^32^; axial stretch and distensibility decline progressively with disease severity in fibrillin-1-deficient aortas ^33;34^; and pulse-wave velocity increased by 79–124% while the root enlarged by only 18–27% ^35^. Cyclic strain is also reduced in murine aneurysms ^36^, in regions of medial elastin disruption ^37^, and in mice with reduced elastin expression ^38^. These findings suggest that strain changes precede dilation. Wall mechanics have also been linked to where abdominal aortic aneurysms develop, as experimental aneurysms in mice form at sites of maximal curvature and expand in the direction of vessel motion ^36;39^. Cycle-resolved root mechanics may similarly help identify which children, and which regions of the root, are at greatest risk of progression in MFS.

When classifying subject-level disease status using logistic regression, the model combining Z-scores, strain, and heart rate was the only one to exceed 0.9 for both sensitivity and specificity at the prespecified threshold. Because MFS is ultimately diagnosed via genetic and systemic criteria ^1^, the value of such a model lies in triage rather than diagnosis. Among children already referred for echocardiography, the population from which our controls were drawn, an automated flag combining root size and mechanics could prompt specialist review or genetic testing in centers without pediatric aortopathy expertise or where genetic testing is limited. Additional phenotypic evidence when an *FBN1* variant of uncertain significance is identified could also be useful when considering patient treatment options.

Pediatric MFS is relatively uncommon with a prevalence of about 6.5 per 100,000 live births and only a quarter of them being diagnosed by 6.5 years of age ^40^. Because of the low MFS prevalence, this cohort is relatively small and from a single center. The reference standard, however, was intentionally rigorous with the manual segmentation of every frame of a full cardiac cycle followed by review by a pediatric cardiologist, enabling frame-wise validation. The size of the groups is comparable to those of previous studies of aortic mechanics in pediatric MFS ^25;26^. Participant-level cross-validation and bootstrap confidence intervals were used to limit optimistic bias in small imaging datasets ^10^, and agreement was assessed against independent clinical diameter measurements. While adding more pediatric patient data could be beneficial for external validation given that frame-wise PLAX measurement models often lose accuracy when utilized on new data from other clinical sites, the focus of this manuscript was on method development and validation on a moderately sized patient cohort ^41^.

Because true aortic stiffness estimates require measurements of vessel loading, our kinematic assessment focused on pulsatile distention or strain. Given that children with MFS have higher central pulse pressure than controls^42^, a vessel would be expected to display an increase in strain when the load increased. Tall stature is part of the MFS phenotype rather than an external confounder, prepubertal sex differences in distensibility are small ^43^, age was matched, and the small heart-rate difference has a negligible effect on stiffness ^44^. Thus, the reduction in strain we observed here is very likely due to changes in the vessel itself and not due to loading changes.

Decisions about imaging intervals and institution of medical therapies in children with aortopathy are driven largely by aortic root diameter, expressed as a Z-score, yet that classification depends on the reference equation used. Current techniques provide a wide range of diametric changes that are considered dilation, from as low as 20% to as high as 35% ^45^. In the abdominal aorta, circumferential cyclic strain was similar in mice, rats, rabbits, pigs and humans despite large differences in body size, because wall displacement remained proportional to vessel diameter ^46^. Strain might therefore be less sensitive to body size, and complement diameter-based assessment, although the elastic properties of the aorta still change with age and height in children ^23^. Clinical use of such measures has been limited in part by the poor reproducibility of manual measurement, with intraclass correlation coefficients of 0.59–0.71 for echocardiographic stiffness indices, compared with 0.99 for maximal aortic root diameter ^2^.

Since surveillance echocardiograms already contain the required cine loops, AORTA allows root mechanics and phase-specific diameters to be obtained from routine care without additional acquisition time, cost, or radiation. Further, because only the standard PLAX view is required, this type of standardized aortic assessment could be extended to lower-resource settings. Archived serial examinations can also be re-analyzed to determine whether strain measured in early childhood predicts subsequent root growth and dissection, without a decade of prospective follow-up. Because the pipeline makes no genotype-specific assumptions, it could be applicable to Loeys–Dietz Syndrome, vascular Ehlers–Danlos Syndrome, and bicuspid aortic valve aortopathy ^47^, in which a functional marker may be most informative when diameters overlap. As with strain-guided cardioprotection ^48;49^ and AI-assisted evaluation of ventricular function ^50;51^, prospective randomized evaluation will ultimately determine the clinical utility of AI-assisted aortic quantification.

In summary, validated automated measurement of cycle-resolved aortic root mechanics now allows clinicians to determine whether aortic root kinematics measured in early childhood predict subsequent root growth and clinical cardiovascular events. If they do, strain could be reported alongside diameters at each surveillance echocardiogram and used to individualize both imaging intervals and the timing of prophylactic surgery. Since AORTA can provide reproducible, phase-specific root diameters from images already acquired in routine care, continued development and implementation could lead to direct improvements in aortopathy patient treatment and outcomes.

## Methods

### Study design and participants

This retrospective study used PLAX echocardiographic cine loops from 90 pediatric participants, 45 with MFS and 45 controls, identified through review of clinical imaging records at Indiana University Health’s Riley Hospital for Children. MFS was defined by the revised Ghent criteria ^1^ or a pathogenic *FBN1* variant. Controls had normal aortic root and valve morphology on clinically indicated cardiac imaging performed for indications including chest pain, syncope, or a family history of cardiovascular disease. The study was approved by the Indiana University Institutional Review Board (protocol 1509977311), which granted a waiver of informed consent, assent and Health Insurance Portability and Accountability Act (HIPAA) authorization for this retrospective review. Clinical variables comprised age, sex, height, weight and heart rate; BSA and BMI were calculated from height and weight, and heart rate was taken from the vital signs recorded at the echocardiography visit. Aortic root walls were annotated in all 90 participants using a custom annotation tool. Independent cardiologist measurements of aortic root diameters were available for 36 participants (18 with MFS and 18 controls), who formed the evaluation cohort.

### Manual annotation

One cardiac cycle, from end systole to the following end systole, was selected from each cine loop. In each frame, the annular plane and the upper and lower aortic walls were annotated, each wall as a cubic B-spline curve, and ground-truth masks were generated from the segment of each curve between the annulus and the sinotubular junction and reviewed by a board-certified pediatric cardiologist (BJL).

### Network architecture

AORTA maps a video tensor *X* ∈ ℝ^*B×T×C×H×W*^, with batch size *B, T* frames, *C* channels, height *H* and width *W*, to auxiliary masks, landmark heatmaps and coordinate-based aortic wall geometry. Each frame is resized to 384 *×*384 pixels and encoded by a ConvNeXt-V2 base encoder with layer normalization, initialized with ImageNet-pretrained weights ^52;53^. The deepest feature map is processed by forward and backward convolutional long short-term memory (ConvLSTM) units ^54^. For input feature *X*_*t*_, hidden state *H*_*t−*1_ and cell state *C*_*t−*1_,

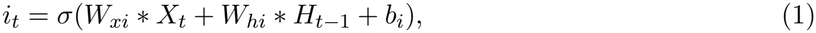

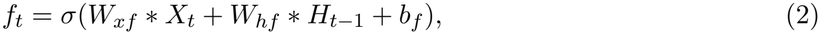

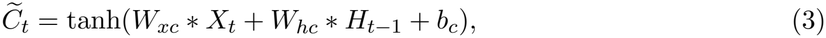

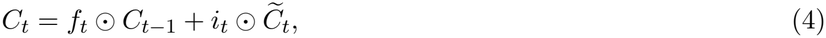

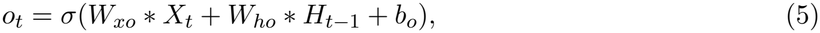

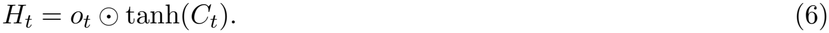

Forward and backward hidden states are concatenated and projected through a 1*×*1 convolution:

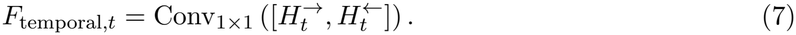

### Anatomy-aware geometry prediction

AORTA retains auxiliary landmark and mask heads while deriving measurements from a differentiable wall-geometry head. The landmark head predicts Gaussian heatmap targets for annular and sinotubular-junction wall endpoints ^55^:

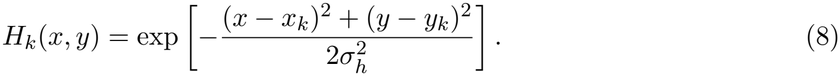

The geometry head predicts heatmaps for five B-spline control points per wall. Control-point heatmaps are interpolated to a 48 *×* 48 grid and converted to normalized coordinates by differentiable spatial soft-argmax:

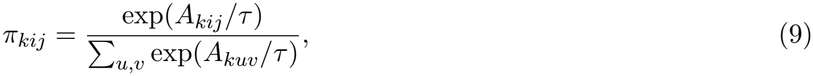

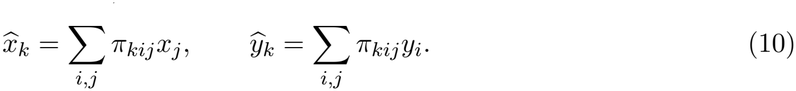

With fixed open-uniform cubic B-spline basis *B ∈*ℝ^100*×*5^ and control points *C ∈*ℝ^2*×*5*×*2^,

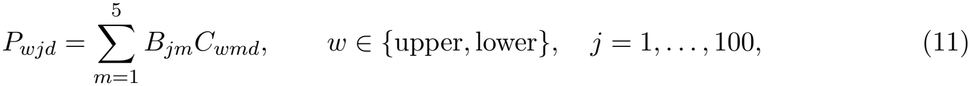

yielding 100 sampled points per wall.

### Spatial guidance and optimization objective

Predicted landmark heatmaps are interpolated to the spatial resolution of decoder skip feature *F*_skip_. The guided skip feature is

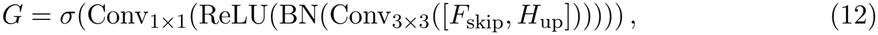

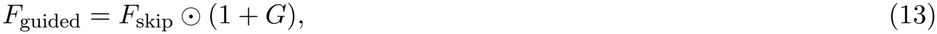

where BN is batch normalization and ReLU is the rectified linear unit.

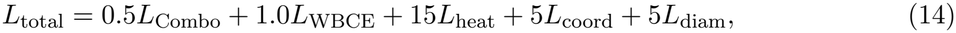

where *L*_Combo_ is the equally weighted sum of binary cross-entropy and Dice loss on the mask^56;57^, *L*_WBCE_ is binary cross-entropy with an elevenfold weight on pixels along the ground-truth boundary, *L*_heat_ is the mean squared error of the landmark heatmaps, *L*_coord_ is the Smooth L1 loss of the wall coordinates ^58^, and *L*_diam_ is the L1 difference between predicted and ground-truth distances between corresponding upper- and lower-wall points.

### Training and inference

Models were evaluated with five-fold cross-validation over the 36 participants with cardiologist measurements, stratified by diagnosis and sex. In each fold, the held-out participants formed the test set, and all remaining participants, including those without cardiologist measurements, were divided into training (85%) and validation (15%) sets stratified by diagnosis and sex, so that each evaluated participant was analyzed by a model that had not seen any of their frames. Training used the annotated frames, AdamW (learning rate 10^−4^, weight decay 10^−4^), a batch size of 4, cosine annealing over at most 100 epochs, bfloat16 autocast and gradient clipping at a maximum norm of 1.0. The checkpoint with the lowest validation loss was retained, and training stopped after 20 epochs without improvement. If an epoch produced non-finite losses, the best weights were restored and the learning rate halved, and one fold was retrained with a learning rate of 5 *×* 10^−5^.

For inference, centered temporal windows of length *T* = 3 were passed through the model, and the center-frame output was retained; at sequence boundaries, the first or last frame was repeated. AORTA measurements were computed directly from predicted wall coordinates using common width definitions at the annulus, SoV and STJ.

### Comparison models

U-Net, PanEcho and DeepLabV3 were trained with the same five folds as AORTA. PanEcho was adapted for segmentation with a head of two fully connected layers mapping each 768-dimensional frame embedding to a 14 *×* 14 grid of logits, upsampled bilinearly to 224 *×* 224 pixels, and the full network was fine-tuned with the Tversky loss (*α* = 0.3, *β* = 0.7), Adam (learning rate 3 *×* 10^−4^), a batch size of 8 and 40 epochs. DeepLabV3 with a MobileNetV3-Large backbone, initialized with COCO-pretrained weights, was fine-tuned at 256*×*256 pixels with an equally weighted binary cross-entropy and Dice loss, AdamW (learning rate 3 *×* 10^−4^), a batch size of 4 and 15 epochs. For both, the checkpoint with the highest validation Dice was retained. MedSAM2 (SAM2.1-Hiera-Tiny) was used without training on our data. Ground-truth masks for the first end-systolic, end-diastolic and second end-systolic frames of each cycle were supplied as prompts and propagated to the remaining frames, and these three frames were excluded from its segmentation metrics. Diameters for all models were computed from the predicted masks with the same measurement code.

### Aortic measurements, Z-scores and strain

Frame-wise diameters were extracted at the annulus, SoV and STJ. BSA was calculated using the Haycock equation ^59^,

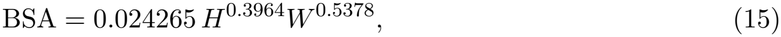

where *H* is height in centimetres and *W* is weight in kilograms. Z-scores for the annulus, SoV and STJ were calculated with the Boston Children’s Hospital equations ^60^, which normalize diameters to BSA.

Green–Lagrange strain was computed from stretch *λ* = *q/q*_0_ as *E* = (*λ*^2^ −1)*/*2^61^. Circumferential strain used diameter *D*(*t*) and longitudinal strain used extracted centerline length *L*(*t*):

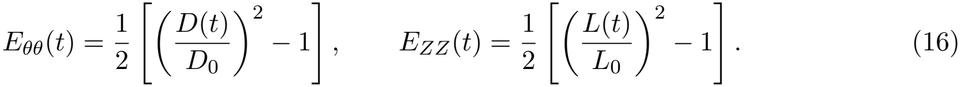

For SoV circumferential strain, the reference and evaluation frames were the frames of minimum and maximum mean cross-sectional diameter in the tracked cycle. Longitudinal and radial strain used the corresponding frames after geometry-consistency filtering. Radial strain was inferred from incompressibility rather than from measured wall thickness. With stretch ratios *λ*_*θ*_, *λ*_*Z*_ and *λ*_*R*_, *λ*_*θ*_*λ*_*Z*_*λ*_*R*_ = 1, so

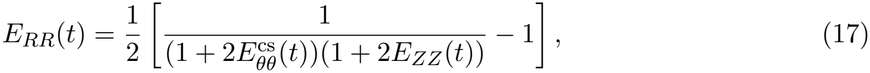

where 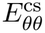 is the circumferential strain of the mean of 200 cross-sectional widths rather than the SoV-specific strain. *E*_*RR*_ is therefore fully determined by 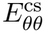 and *E*_*ZZ*_ and was not treated as an independent outcome.

### Statistics and reproducibility

Participants, not frames, were the independent units of analysis. Segmentation metrics are summarized as mean *±* sample standard deviation (SD) across 36 participants per model, with Hausdorff distance expressed in centimetres. The robust peak SoV diameter is the observed valid frame nearest the 95th percentile of the tracked diameter series; its agreement with the independent manual maximal diameter was quantified with the two-way random-effects, absolute-agreement, single-measure ICC(2,1), predictive *R*^2^ and MAE, with bootstrap 95% confidence intervals from 2,000 participant resamples. Supplementary Fig. 2 uses raw maximal diameters; its regression *R*^2^ is the squared correlation of a fitted linear relationship, Bland–Altman bias is model minus manual, and limits of agreement are bias *±*1.96 SD of the differences.

Participant characteristics were compared with two-sided Mann–Whitney U tests, except sex, which was compared with Fisher’s exact test. Group comparisons of diameters, lengths and strain in the 36 participants in the evaluation cohort used two-sided Mann–Whitney U tests with continuity correction (asymptotic calculation), which do not assume normality of the skewed strain distributions. *p* values are reported without adjustment for multiplicity, and *p <* 0.05 is used descriptively rather than as a confirmatory threshold. Box plots show the median, interquartile range and whiskers extending to the most extreme observations within 1.5 interquartile ranges, with individual values overlaid.

Outliers were defined as values more than 1.5 interquartile ranges below the first quartile or above the third quartile of the corresponding model or group distribution. All outliers were retained in every analysis, table and summary statistic. Representative examples in Figs 2–4 were selected from participants whose AORTA value for the ranking metric (Dice in Fig. 2; absolute cycle-peak diameter error in Figs 3 and 4) was not an outlier, so the examples labelled worst show the poorest non-outlying case. For legibility, the vertical axes of Figs 2f and 5d do not extend to every outlying value. Nine Hausdorff distances lie above the plotted range of Fig. 2f (U-Net 2.75, 3.18 and 23.45 cm; MedSAM2 1.90, 3.27 and 9.08 cm; DeepLabV3+ 2.23, 2.57 and 3.04 cm), and two control strain values (*E*_*θθ*_ 75% and 83%) lie above that of Fig. 5d. Supplementary Fig. 1 shows the segmentation metrics with every value plotted.

Logistic-regression classifiers were evaluated with participant-level leave-one-out cross-validation in the 36 participants in the evaluation cohort. Within each training fold, missing predictors were median-imputed and standardized using training data only, and models used L2 regularization with inverse regularization strength *C* = 0.5. Feature sets (Table 4) were D, Z, H, D+S, D+Z, Z+S and Z+S+H, where D and Z comprise the minimum and maximum diameters and the corresponding Z-scores at the annulus, SoV and STJ, S comprises peak *E*_*θθ*_, *E*_*ZZ*_ and *E*_*RR*_, and H is heart rate. Height and weight were not direct predictors, although they enter the BSA normalization used to calculate Z-scores. ROC curves and empirical AUCs use pooled out-of-fold probabilities, with bootstrap 95% confidence intervals; Table 4 reports the mean and SD of the bootstrap AUC distribution. Sensitivity and specificity use the fixed probability threshold of 0.50 rather than a post hoc threshold. Coefficient shares are the mean absolute standardized coefficients across folds, normalized to sum to 100%.

## Code availability

Custom code for preprocessing, fold generation, model training and inference, contour extraction, measurement calculation, strain analysis, classification and figure generation may be made available by the corresponding authors upon request. Model weights, configuration files, environment specifications, random seeds and a minimal inference example may be included where institutional policy permits.

## Data availability

Source echocardiograms contain protected health information and are not publicly available. De-identified derived measurements sufficient to reproduce the reported statistical analyses and figures may be made available by the corresponding authors upon reasonable request, subject to institutional review board approval and applicable data-use agreements.

## Acknowledgements

This work was supported by the National Institutes of Health (R01HL171631 to B.J.L.) and the American Heart Association (https://doi.org/10.58275/AHA.26PRE1556557.pc.gr.240710 to S.P.M.). The funders played no role in study design, data collection, analysis and interpretation of data, or the writing of this manuscript.

## Author contributions

S.P.M. developed the analysis pipeline, analyzed results, generated figures, and drafted the manuscript. O.C. contributed to architecture design, implementation and figure generation for the manuscript. J.K., Y.C., S.Y., J.Z., J.P., J.V., F.D. and P.G. contributed to data processing, annotation or analysis. B.J.L. provided clinical expertise and reference-measurement validation. C.J.G. supervised the study. All authors reviewed and approved the manuscript.

## References

[1] Loeys, B. L. et al. The revised Ghent nosology for the Marfan syndrome. J. Med. Genet. 47, 476–485 (2010). doi:10.1136/jmg.2009.072785.

[2] Selamet Tierney, E. S. et al. Echocardiographic methods, quality review, and measurement accuracy in a randomized multicenter clinical trial of Marfan syndrome. J. Am. Soc. Echocardiogr. 26, 657–666 (2013). doi:10.1016/j.echo.2013.02.018.

[3] Kiotsekoglou, A. et al. Assessment of aortic stiffness in Marfan syndrome using two-dimensional and Doppler echocardiography. Echocardiography 28, 29–37 (2011). doi:10.1111/j.1540-8175.2010.01241.x.

[4] Selamet Tierney, E. S. et al. Influence of aortic stiffness on aortic root growth rate and outcome in patients with the Marfan syndrome. Am. J. Cardiol. 121, 1094–1101 (2018). doi:10.1016/j.amjcard.2018.01.016.

[5] Damen, F. W., Ghajar-Rahimi, E., Lai, D., Goergen, C. J. & Landis, B. J. A novel echocardiography feature-tracking algorithm for stabilized frame-to-frame extraction of aortic root diameters in the parasternal long axis. J. Am. Soc. Echocardiogr. 38, 44–47 (2025). doi:10.1016/j.echo.2024.09.005.

[6] Madani, A., Arnaout, R., Mofrad, M. & Arnaout, R. Fast and accurate view classification of echocardiograms using deep learning. npj Digit. Med. 1, 6 (2018). doi:10.1038/s41746-017-0013-1.

[7] Ghorbani, A. et al. Deep learning interpretation of echocardiograms. npj Digit. Med. 3, 10 (2020). doi:10.1038/s41746-019-0216-8.

[8] Madani, A., Ong, J. R., Tibrewal, A. & Mofrad, M. R. K. Deep echocardiography: data-efficient supervised and semi-supervised deep learning towards automated diagnosis of cardiac disease. npj Digit. Med. 1, 59 (2018). doi:10.1038/s41746-018-0065-x.

[9] Painchaud, N., Duchateau, N., Bernard, O. & Jodoin, P.-M. Echocardiography segmentation with enforced temporal consistency. IEEE Trans. Med. Imaging 41, 2867–2878 (2022). doi:10.1109/TMI.2022.3173669.

[10] Varoquaux, G. & Cheplygina, V. Machine learning for medical imaging: methodological failures and recommendations for the future. npj Digit. Med. 5, 48 (2022). doi:10.1038/s41746-022-00592-y.

[11] Collins, G. S. et al. TRIPOD+AI statement: updated guidance for reporting clinical prediction models that use regression or machine learning methods. BMJ 385, e078378 (2024). doi:10.1136/bmj-2023-078378.

[12] Holste, G. et al. Complete AI-enabled echocardiography interpretation with multitask deep learning. JAMA (2025). doi:10.1001/jama.2025.8731.

[13] Mołek-Dziadosz, P. et al. Real-life clinical validation of artificial intelligence-assisted echocardiography for aortic root and left ventricular outflow tract measurements against human readers and cardiac magnetic resonance. Eur. Heart J. Digit. Health 7, ztag126 (2026). doi:10.1093/ehjdh/ztag126.

[14] Reddy, C. D., Lopez, L., Ouyang, D., Zou, J. Y. & He, B. Video-based deep learning for automated assessment of left ventricular ejection fraction in pediatric patients. J. Am. Soc. Echocardiogr. 36, 482–489 (2023). doi:10.1016/j.echo.2023.01.015.

[15] Bai, W. et al. Recurrent neural networks for aortic image sequence segmentation with sparse annotations. In Medical Image Computing and Computer Assisted Intervention – MICCAI 2018, Lecture Notes in Computer Science 11073, 586–594 (2018). doi:10.1007/978-3-030-00937-3_67.

[16] Bohoran, T. A. et al. Resource efficient aortic distensibility calculation by end to end spatiotemporal learning of aortic lumen from multicentre multivendor multidisease CMR images. Sci. Rep. 13, 21794 (2023). doi:10.1038/s41598-023-48986-6.

[17] Kaiser, T., Kellenberger, C. J., Albisetti, M., Bergsträsser, E. & Valsangiacomo Buechel, E. R. Normal values for aortic diameters in children and adolescents—assessment in vivo by contrast-enhanced CMR-angiography. J. Cardiovasc. Magn. Reson. 10, 56 (2008). doi:10.1186/1532-429X-10-56.

[18] van Elsäcker, E. et al. Growth of the aortic root in children and young adults with Marfan syndrome. Open Heart 9, e002097 (2022). doi:10.1136/openhrt-2022-002097.

[19] Saura, D. et al. Two-dimensional transthoracic echocardiographic normal reference ranges for proximal aorta dimensions: results from the EACVI NORRE study. Eur. Heart J. Cardiovasc. Imaging 18, 167–179 (2017). doi:10.1093/ehjci/jew053.

[20] Lopez, L. et al. Recommendations for quantification methods during the performance of a pediatric echocardiogram: a report from the Pediatric Measurements Writing Group of the American Society of Echocardiography Pediatric and Congenital Heart Disease Council. J. Am. Soc. Echocardiogr. 23, 465–495 (2010). doi:10.1016/j.echo.2010.03.019.

[21] Voigt, J.-U. et al. Definitions for a common standard for 2D speckle tracking echocardiography: consensus document of the EACVI/ASE/Industry Task Force to standardize deformation imaging. J. Am. Soc. Echocardiogr. 28, 183–193 (2015). doi:10.1016/j.echo.2014.11.003.

[22] Farsalinos, K. E. et al. Head-to-head comparison of global longitudinal strain measurements among nine different vendors: the EACVI/ASE inter-vendor comparison study. J. Am. Soc. Echocardiogr. 28, 1171–1181.e2 (2015). doi:10.1016/j.echo.2015.06.011.

[23] Voges, I. et al. Normal values of aortic dimensions, distensibility, and pulse wave velocity in children and young adults: a cross-sectional study. J. Cardiovasc. Magn. Reson. 14, 77 (2012). doi:10.1186/1532-429X-14-77.

[24] Hauser, M., Kühn, A., Petzuch, K., Wolf, P. & Vogt, M. Elastic properties of the ascending aorta in healthy children and adolescents: age-related reference values for aortic wall stiffness and distensibility obtained on M-mode echocardiography. Circ. J. 77, 3007–3014 (2013). doi:10.1253/circj.CJ-13-0652.

[25] Akazawa, Y. et al. Decreased aortic elasticity in children with Marfan syndrome or Loeys-Dietz syndrome. Circ. J. 80, 2369–2375 (2016). doi:10.1253/circj.CJ-16-0739.

[26] Baumgartner, D. et al. Diagnostic power of aortic elastic properties in young patients with Marfan syndrome. J. Thorac. Cardiovasc. Surg. 129, 730–739 (2005). doi:10.1016/j.jtcvs.2004.07.019.

[27] Weismann, C. G., Hlebowicz, J., Åkesson, A., Liuba, P. & Hanseus, K. Comprehensive characterization of arterial and cardiac function in Marfan syndrome—can biomarkers help improve outcome? Front. Physiol. 13, 873373 (2022). doi:10.3389/fphys.2022.873373.

[28] Guala, A. et al. Proximal aorta longitudinal strain predicts aortic root dilation rate and aortic events in Marfan syndrome. Eur. Heart J. 40, 2047–2055 (2019). doi:10.1093/eurheartj/ehz191.

[29] Lacefield, J. C. Physics of ultrasound; Ultrasound imaging. In Diagnostic Radiology Physics: A Handbook for Teachers and Students (eds Dance, D. R., Christofides, S., Maidment, A. D. A. et al.) 291–331 (International Atomic Energy Agency, Vienna, 2014).

[30] Starkoff, B. Ultrasound physical principles in today’s technology. Australas. J. Ultrasound Med. 17, 4–10 (2014). doi:10.1002/j.2205-0140.2014.tb00086.x.

[31] Mitchell, J. R. & Wang, J. J. Expanding application of the Wiggers diagram to teach cardiovascular physiology. Adv. Physiol. Educ. 38, 170–175 (2014). doi:10.1152/advan.00123.2013.

[32] Chen, J. Z. et al. Aortic strain correlates with elastin fragmentation in fibrillin-1 hypomorphic mice. Circ. Rep. 1, 199–205 (2019). doi:10.1253/circrep.CR-18-0012.

[33] Cavinato, C. et al. Progressive microstructural deterioration dictates evolving biomechanical dysfunction in the Marfan aorta. Front. Cardiovasc. Med. 8, 800730 (2021). doi:10.3389/fcvm.2021.800730.

[34] Wu, Y., Dwivedi, K. K., Rother, J., Sumra, M. K. & Wagenseil, J. E. Different physiologic biomechanical metrics correlate with aortic diameter increases in normal maturation compared to aneurysm progression in mice. J. Mech. Behav. Biomed. Mater. 170, 107105 (2025). doi:10.1016/j.jmbbm.2025.107105.

[35] Lee, L. et al. Aortic and cardiac structure and function using high-resolution echocardiography and optical coherence tomography in a mouse model of Marfan syndrome. PLoS One 11, e0164778 (2016). doi:10.1371/journal.pone.0164778.

[36] Goergen, C. J. et al. Influences of aortic motion and curvature on vessel expansion in murine experimental aneurysms. Arterioscler. Thromb. Vasc. Biol. 31, 270–279 (2011). doi:10.1161/ATVBAHA.110.216481.

[37] Cebull, H. L., Soepriatna, A. H., Boyle, J. J., Rothenberger, S. M. & Goergen, C. J. Strain mapping from four-dimensional ultrasound reveals complex remodeling in dissecting murine abdominal aortic aneurysms. J. Biomech. Eng. 141, 060907 (2019). doi:10.1115/1.4043075.

[38] Goergen, C. J., Li, H. H., Francke, U. & Taylor, C. A. Induced chromosome deletion in a Williams-Beuren syndrome mouse model causes cardiovascular abnormalities. J. Vasc. Res. 48, 119–129 (2011). doi:10.1159/000316808.

[39] Goergen, C. J. et al. In vivo quantification of murine aortic cyclic strain, motion, and curvature: implications for abdominal aortic aneurysm growth. J. Magn. Reson. Imaging 32, 847–858 (2010). doi:10.1002/jmri.22331.

[40] Groth, K. A. et al. Prevalence, incidence, and age at diagnosis in Marfan syndrome. Orphanet J. Rare Dis. 10, 153 (2015). doi:10.1186/s13023-015-0369-8.

[41] Duffy, G. et al. High-throughput precision phenotyping of left ventricular hypertrophy with cardiovascular deep learning. JAMA Cardiol. 7, 386–395 (2022). doi:10.1001/jamacardio.2021.6059.

[42] Grillo, A. et al. Impaired central pulsatile hemodynamics in children and adolescents with Marfan syndrome. J. Am. Heart Assoc. 6, e006815 (2017). doi:10.1161/JAHA.117.006815.

[43] Mizrak, I. et al. Aortic distensibility is equal in prepubertal girls and boys and increases with puberty in girls. Am. J. Physiol. Heart Circ. Physiol. 323, H312–H321 (2022). doi:10.1152/ajpheart.00097.2022.

[44] Tan, I. et al. Heart rate dependency of large artery stiffness. Hypertension 68, 236–242 (2016). doi:10.1161/HYPERTENSIONAHA.116.07462.

[45] Rutten, D. W. E. et al. Comparability of different Z-score equations for aortic root dimensions in children with Marfan syndrome. Cardiol. Young 31, 1962–1968 (2021). doi:10.1017/S1047951121001311.

[46] Goergen, C. J., Johnson, B. L., Greve, J. M., Taylor, C. A. & Zarins, C. K. Increased anterior abdominal aortic wall motion: possible role in aneurysm pathogenesis and design of endovascular devices. J. Endovasc. Ther. 14, 574–584 (2007). doi:10.1177/152660280701400421.

[47] Isselbacher, E. M. et al. 2022 ACC/AHA guideline for the diagnosis and management of aortic disease: a report of the American Heart Association/American College of Cardiology Joint Committee on Clinical Practice Guidelines. Circulation 146, e334–e482 (2022). doi:10.1161/CIR.0000000000001106.

[48] Thavendiranathan, P. et al. Strain-guided management of potentially cardiotoxic cancer therapy. J. Am. Coll. Cardiol. 77, 392–401 (2021). doi:10.1016/j.jacc.2020.11.020.

[49] Negishi, T. et al. Cardioprotection using strain-guided management of potentially cardiotoxic cancer therapy: 3-year results of the SUCCOUR trial. JACC Cardiovasc. Imaging 16, 269–278 (2023). doi:10.1016/j.jcmg.2022.10.010.

[50] He, B. et al. Blinded, randomized trial of sonographer versus AI cardiac function assessment. Nature 616, 520–524 (2023). doi:10.1038/s41586-023-05947-3.

[51] Lee, K. K. et al. AI echo INSIGHT study: a prospective blinded randomized trial of artificial intelligence echocardiogram interpretation. Contemp. Clin. Trials 169, 108431 (2026). doi:10.1016/j.cct.2026.108431.

[52] Woo, S. et al. ConvNeXt V2: co-designing and scaling ConvNets with masked autoencoders. In Proc. IEEE/CVF Conf. Comput. Vis. Pattern Recognit. 16133–16142 (2023). doi:10.48550/arXiv.2301.00808.

[53] Ba, J. L., Kiros, J. R. & Hinton, G. E. Layer normalization. arXiv 1607.06450 (2016). doi:10.48550/arXiv.1607.06450.

[54] Shi, X. et al. Convolutional LSTM network: a machine learning approach for precipitation nowcasting. Adv. Neural Inf. Process. Syst. 28 (2015). doi:10.48550/arXiv.1506.04214.

[55] Newell, A., Yang, K. & Deng, J. Stacked hourglass networks for human pose estimation. In Computer Vision–ECCV 2016 483–499 (2016). doi:10.1007/978-3-319-46484-8_29.

[56] Milletari, F., Navab, N. & Ahmadi, S.-A. V-Net: fully convolutional neural networks for volumetric medical image segmentation. In Fourth International Conference on 3D Vision 565–571 (2016). doi:10.1109/3DV.2016.79.

[57] Taghanaki, S. A. et al. Combo loss: handling input and output imbalance in multi-organ segmentation. Comput. Med. Imaging Graph. 75, 24–33 (2019). doi:10.1016/j.compmedimag.2019.04.005.

[58] Girshick, R. Fast R-CNN. In Proc. IEEE Int. Conf. Comput. Vis. 1440–1448 (2015). doi:10.1109/ICCV.2015.169.

[59] Haycock, G. B., Schwartz, G. J. & Wisotsky, D. H. Geometric method for measuring body surface area: a height-weight formula validated in infants, children, and adults. J. Pediatr. 93, 62–66 (1978).

[60] Colan, S. D. et al. Validation and re-evaluation of a discriminant model predicting anatomic suitability for biventricular repair in neonates with aortic stenosis. J. Am. Coll. Cardiol. 47, 1858–1865 (2006). doi:10.1016/j.jacc.2006.02.020.

[61] Humphrey, J. D. Cardiovascular Solid Mechanics: Cells, Tissues, and Organs. Springer, New York (2002).

