## Supplemental Figures 1-4 for "Automated aortic kinematic quantification from echocardiograms of pediatric patients with Marfan Syndrome"

[1]Weldon School of Biomedical Engineering, Purdue University, West Lafayette, IN, USA
[2]College of Science, Purdue University, West Lafayette, IN, USA
[3]Polytechnic Institute, Purdue University, West Lafayette, IN, USA
[4]Yale School of Medicine, New Haven, CT, USA
[*]Correspondence: cgoergen@purdue.edu, benjamin.landis@yale.edu


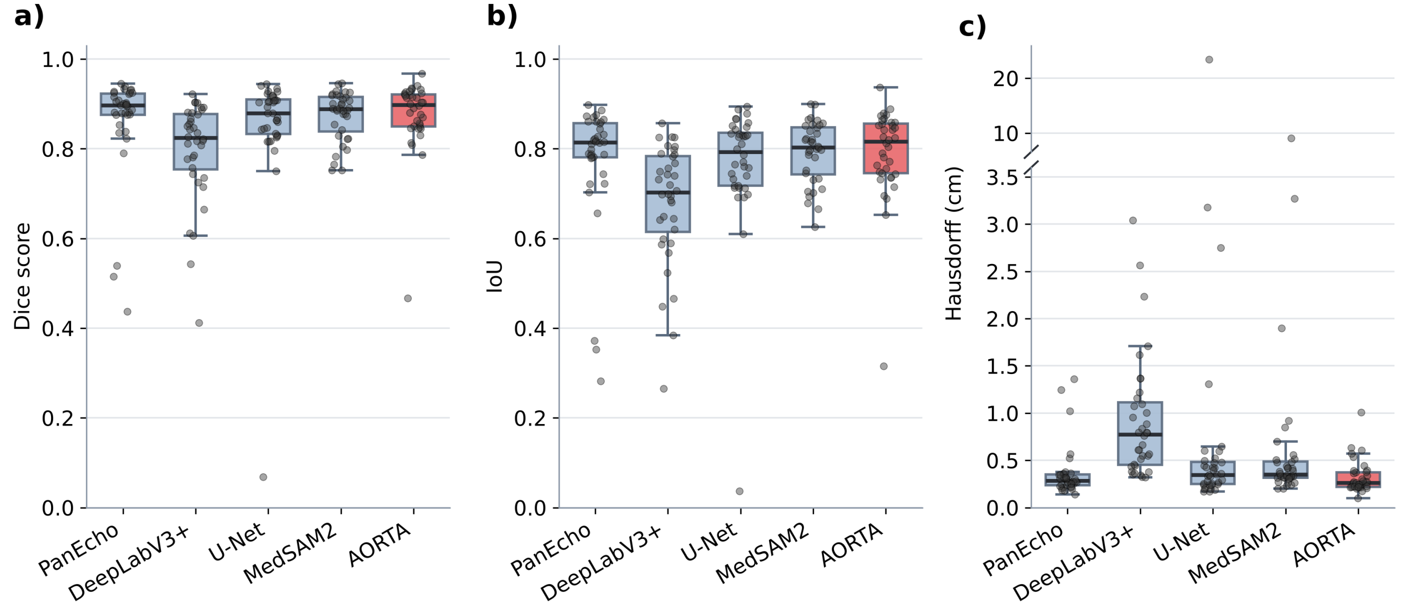


**Supplementary Figure 1. Participant-level segmentation performance over the full range of values.** **a**, Dice coefficient; **b**, IoU; **c**, Hausdorff distance (cm), for 36 participants per model. The panels show the data of Fig. 2d–f with every value plotted, and the Hausdorff axis is broken so that all values remain legible. Boxes show medians and interquartile ranges, whiskers extend to the furthest values within 1.5 interquartile ranges of the box, and points represent participants. AORTA, AI-Optimized Root Temporal Analysis; AI, artificial intelligence; IoU, intersection over union.

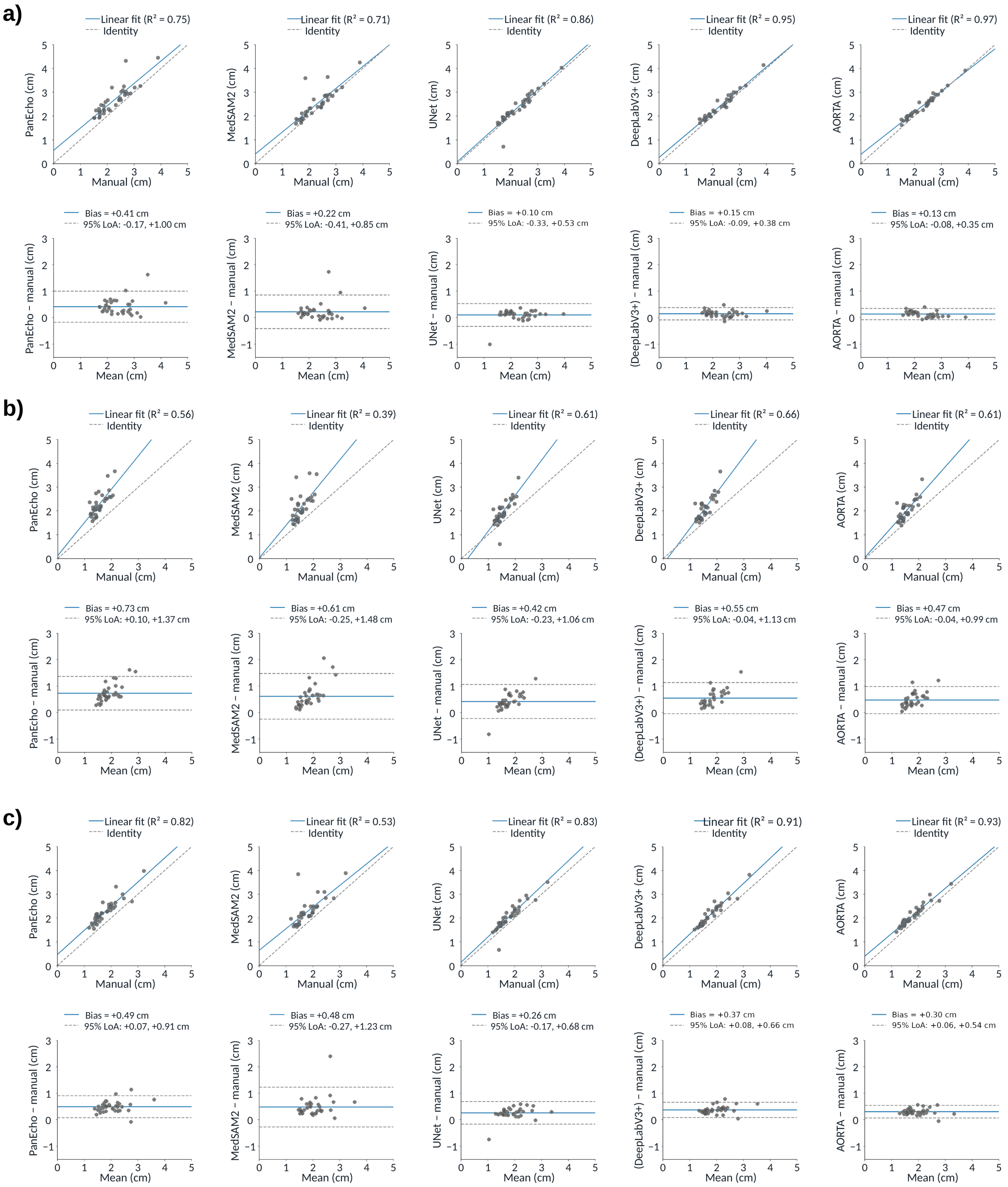


**Supplementary Figure 2. Model-to-manual diameter agreement varies across aortic-root sites.** **a**, Sinus of Valsalva (SoV); **b**, annulus; **c**, sinotubular junction (STJ). For each site, linear-regression plots (top) and Bland–Altman plots (bottom) are shown for PanEcho, MedSAM2, U-Net, DeepLabV3+ and AORTA. Dots represent paired participant measurements. In the regression plots, the blue line is the fitted regression and the dashed grey line is the line of identity; the displayed $R^2$ is the squared correlation of the fitted relationship. In the Bland–Altman plots, the solid line shows the bias (model minus manual) and dashed lines show bias $\pm 1.96$ SD. All panels share the same axis limits. These plots use raw maximal diameters; the cycle-peak endpoint in Fig. 3 uses the frame nearest the 95th percentile of the tracked diameter series. AORTA, AI-Optimized Root Temporal Analysis; AI, artificial intelligence; SD, standard deviation; SoV, sinus of Valsalva; STJ, sinotubular junction.

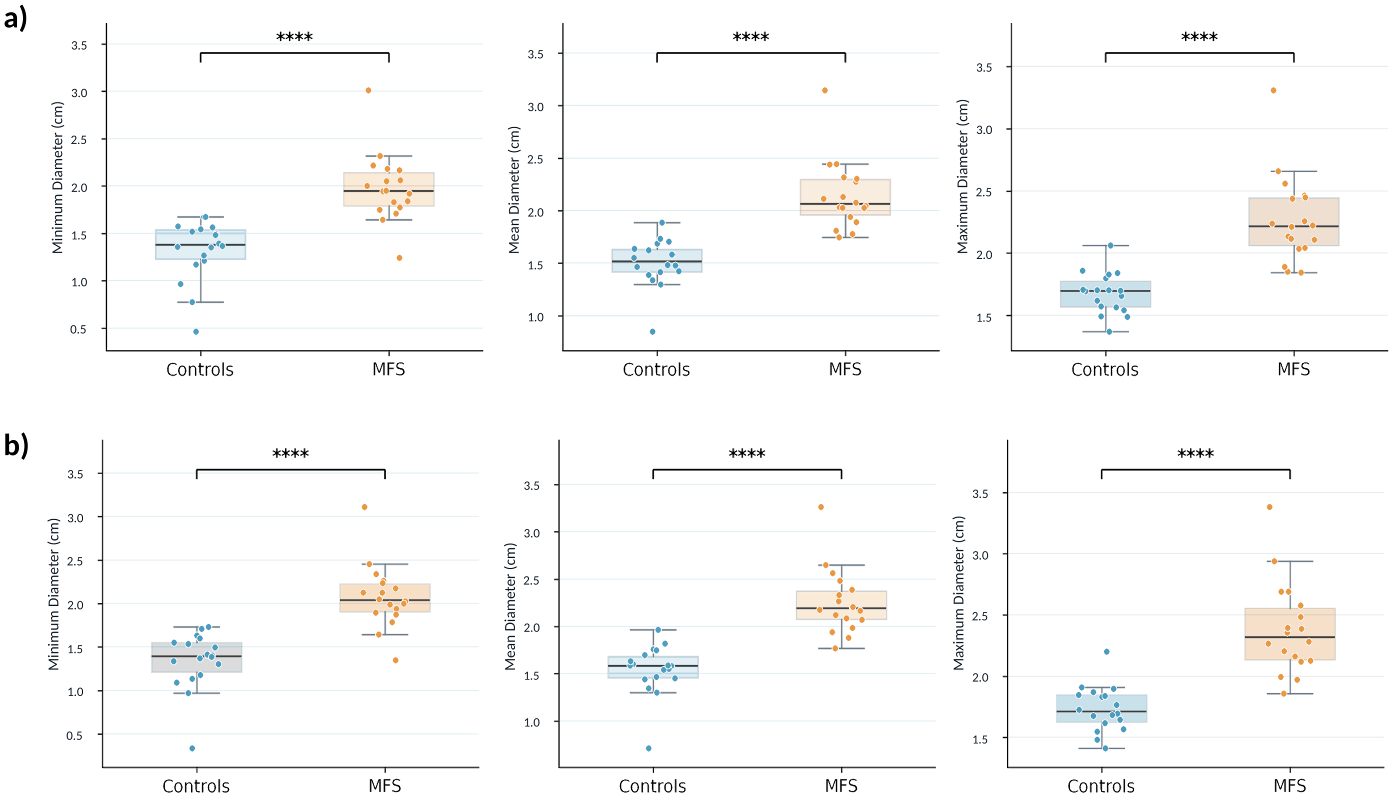


**Supplementary Figure 3. Marfan syndrome is associated with larger annular and sinotubular-junction diameters.** **a**, Annulus; **b**, sinotubular junction. Columns show minimum, mean and maximum diameter. Blue and orange dots represent 18 controls and 18 participants with Marfan syndrome (MFS), respectively. Boxes show medians and interquartile ranges, whiskers extend to the furthest values within 1.5 interquartile ranges of the box, and all individual observations are displayed. Two-sided Mann–Whitney U tests with continuity correction, unadjusted for multiplicity; $^{*}p < 0.05$, $^{**}p < 0.01$, $^{***}p < 0.001$, $^{****}p < 0.0001$. MFS, Marfan syndrome.

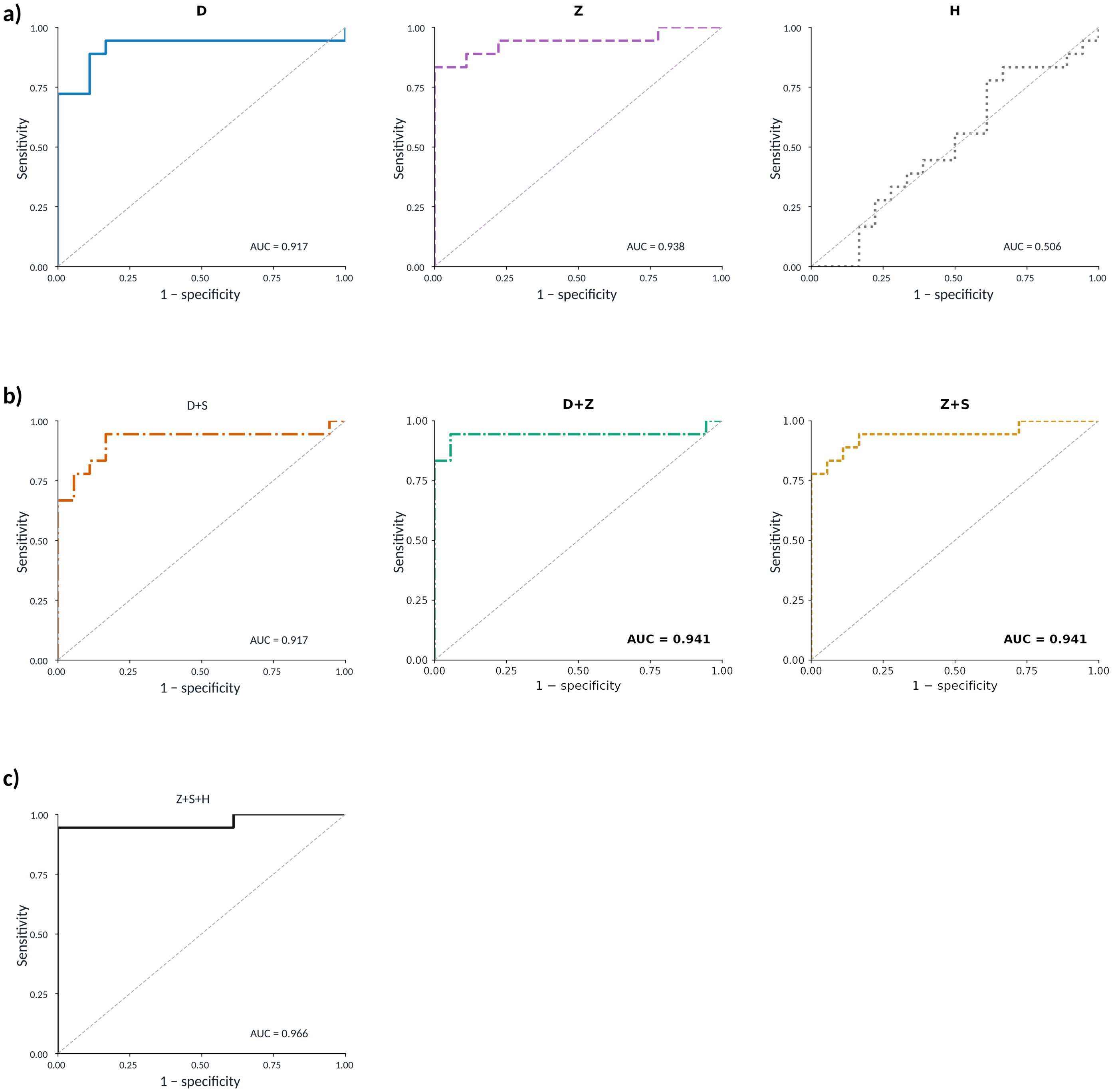


**Supplementary Figure 4. The combined Z-score, strain and heart-rate classifier shows the highest exploratory discrimination.** Pooled leave-one-out ROC curves for each feature set: **a**, single feature groups (D, Z and H); **b**, two-group combinations (D+S, D+Z and Z+S); **c**, Z+S+H. D, diameters; Z, Z-scores; S, strain; H, heart rate. Curves use out-of-fold probabilities from 36 participants (18 per group); grey diagonals indicate chance discrimination. Empirical AUCs are printed within each panel. AUC, area under the ROC curve; ROC, receiver operating characteristic.

### Supplementary video legends

**Supplementary Video 1. AORTA tracks aortic-root geometry through a representative control cardiac cycle.** Frame-resolved aortic-root segmentation and geometry. AORTA, AI-Optimized Root Temporal Analysis; AI, artificial intelligence. Mask colours: cyan, ground truth; purple, prediction; blue, overlap. The purple line and upper value show the predicted sinus-of-Valsalva diameter, and the golden-yellow line and lower value show centerline length. Scale bar, 1 cm.

**Supplementary Video 2. AORTA tracks aortic-root geometry through a representative Marfan cardiac cycle.** Frame-resolved aortic-root segmentation and geometry in a child with Marfan syndrome. Colours are as in Supplementary Video 1.
